# Club BCI: A Social Brain Computer Interface Program for Children with Complex Physical Disabilities

**DOI:** 10.64898/2026.11.30.26366431

**Authors:** Vella Kim, Alison Barnfather, Daniel Comaduran Marquez, Melanie Tolensky, Danette Rowley, Adam Luoma, Nicole Ruest, Eli Kinney-Lang, Alicia Hilderley, Adam Kirton

## Abstract

**Purpose:** Brain-computer interfaces (BCIs) enable participation for children with complex physical disabilities. However, opportunities for peer interaction using BCIs are limited. This study examined the implementation outcomes of Club BCI, a novel group program designed to foster social participation among pediatric BCI users.

**Materials and Methods:** A single-arm program evaluation of Club BCI was conducted using the RE-AIM framework. Seven children (8-17 years) with prior BCI experience participated in five weekly 90-minute group sessions featuring BCI-enabled social activities (e.g., video games and art). The primary effectiveness outcome was participation-based goal achievement measured using the Canadian Occupational Performance Measure (COPM). The primary implementation outcome was child engagement, evaluated using the Pediatric Rehabilitation Intervention Measure of Engagement-Observation (PRIME-O). Secondary outcomes included the Children’s Psychosocial Impact of Assisted Devices Scale (PIADS), Children’s Loneliness and Social Dissatisfaction Scale (CLSDS), modified Psychological Sense of School Membership Scale (m-PSSM), and Client Satisfaction Questionnaire (CSQ-8).

**Results:** All seven participants (mean age 13.1, SD 2.9) completed the program. All had quadriplegic cerebral palsy (GMFCS level IV-V). COPM Performance and Satisfaction significantly improved (both *p*=0.016). Child engagement was high (PRIME-O mean 3.4, SD 0.5). Psychosocial impact (PIADS mean 63.0, SD 10.2), sense of belonging (m-PSSM mean 17.2, SD 2.8), and family satisfaction were high (CSQ-8 mean 29.1, SD 1.6). Post-program loneliness was low (CLSDS 61.5, SD 18.1). Sixteen of 22 RE-AIM implementation targets were achieved.

**Conclusion:** Club BCI was successfully implemented and improved social participation outcomes. Group-based BCI programs may support social participation in children with complex physical disabilities.

## 1. Introduction

Participation in play and social activities is fundamental to child development and well-being (Yogman et al., 2018). The United Nations Convention on the Rights of the Child identifies play and leisure as fundamental rights, emphasizing the obligation to ensure equitable opportunities for participation for all children (Convention on the Rights of Persons with Disabilities, 2006). However, children with complex physical disabilities experience disproportionate barriers to play that reflect the lack of accessible physical and social environments and tools to support meaningful engagement (Abid et al., 2023). Indeed, children with cerebral palsy participate less frequently in recreational and social activities compared to their typically developing peers; this is in part due to environmental constraints such as inaccessible play spaces, limited availability of adaptive technologies, and reduced opportunities for social interaction (Kang et al., 2010; Longo et al., 2020). Solutions need to be prioritized, as functioning, fitness, family, and future are interrelated with fun and friends, and these six F-words may all influence children’s development (P. Rosenbaum & Gorter, 2012).

Brain-Computer Interfaces (BCIs) are an emerging access technology that can enable children with complex physical disabilities to interact with their environment. BCIs offer direct communication between the brain and an external device by translating brain activity into control signals (Kinney-Lang et al., 2023; Wolpaw et al., 2002). In bypassing the need for physical movement, BCIs provide an alternative access method for individuals for whom conventional access methods, such as switches, keyboards, or eye-gaze devices do not work. Despite rapid technological progress in adults, people with pediatric-onset conditions have been largely neglected in BCI research (Kirton, 2023). Children with complex disabilities can reliably use BCIs to play games, operate toys, use household devices, and even control power mobility chairs (D. Kelly et al., 2023; Hammond et al., 2025; Jadavji et al., 2021; Orlandi et al., 2021). Current application of BCI in this population is largely limited to participant-staff interactions focused on training and developing specific BCI skills in clinical research settings (Jadavji et al., 2021). BCI integration into peer-oriented environments may offer new and valuable opportunities for social interactions.

In this study, we evaluated a novel clinically delivered group program (“Club BCI”) designed for children with complex disabilities to engage in BCI-based activities within a social, peer-based context. The aims were: 1) to determine whether participation in Club BCI resulted in clinically meaningful improvements in individualized goals; and 2) to evaluate the implementation of Club BCI to support child engagement. We hypothesized that participation in Club BCI would result in clinically meaningful goal achievement and high levels of child engagement.

## 2. Methods

### 2.1. Study Design

This study was a single-arm observational program evaluation. Program evaluation focuses on assessing the delivery and effectiveness of a program within a given context. If proven effective, these data can be used to inform future implementation science studies to sustain, spread, and scale the program. For this study, the Reach, Effectiveness, Adoption, Implementation, and Maintenance (RE-AIM) framework (Glasgow et al., 1999) was selected to guide evaluation.

Ethical approval was obtained from the University of Calgary (REB25-0594). Written informed e-assent and e-consent were obtained from the participants and participants’ parent/legal guardian accordingly using Qualtrics survey software (Qualtrics, Provo, UT). Three caregivers with a child who had previously used BCI in a group setting were involved as patient partners on the research team throughout all research stages, including study design, intervention development, and manuscript development. Their time was remunerated following Canadian guidelines, and one chose to be listed as a co-author (MT) (Tricco et al., 2025). Reporting follows the Guidance for Reporting Involvement of Patients and the Public (GRIPP-2) for patient engagement and STROBE for observational studies (Staniszewska et al., 2017; Vandenbroucke et al., 2007).

### 2.2. Participants and Sample Size

Due to its pilot nature, complex structure, and high staffing and resource needs, this initial version of Club BCI had a maximum enrolment capacity of eight participants, split into two groups of four. This sample size was decided by clinicians based on resources available to support social interactions and BCI. Key considerations were the availability of space, equipment, and staff. Eligibility criteria included: (1) ages 8-17, (2) previous experience of successful BCI use; (3) able to participate in a group setting for 1.5 to 2.0 hours; (4) able to tolerate mild distractions, including noise and the presence of others; (5) a parent/guardian agreeing to remain on site. Participants were identified and recruited through BCI4Kids, a pediatric BCI clinical research program, and the BCI Clinical Service at the Alberta Children’s Hospital (Jadavji et al., 2022).

### 2.3. Equipment

Participants used either the Emotiv Epoc X or Emotiv Flex/Flex 2 (Emotiv, USA) headsets of various cap sizes as previously fitted for clinical services or research studies. The Epoc X is a saline-based, headband-style EEG headset with 14 channels (AF3, F7, F3, FC5, T7, P7, O1, O2, P8, T8, FC6, F4, F8, AF4; sampling rate=128 Hz), while the Emotiv Flex and Flex 2 are a flexible cap headset with 32 channels (sampling rate =256 Hz), from which 14 channels analogous to those of the Epoc X were selected for use. These headsets were selected and fitted by a clinician (DR) based on participants’ anatomical (e.g., head shape, hair thickness) or functional (e.g., involuntary motor movements) needs. Modifications to the headsets were implemented by the clinical team when necessary to ensure compatibility with participants’ unique needs, such as using a combination of felt sensor sizes to accommodate head-shape and/or hair, sewing a strap to fasten hearing aids, including snaps at the base of the headset to secure electrodes, and adding lightweight overcaps to accommodate for different head shapes. The Think2Switch software (Possibility Neurotechnologies, Canada), which utilizes the Emotiv Cortex Software (GitHub: https://github.com/Emotiv/cortex-example) as its backend system, was used at every session to facilitate BCI training and operation. For each participant, this software was run on a Surface Pro (Microsoft, USA) tablet computer which was mounted on rolling stands to provide visual feedback to the user and for ease of use. The equipment and software used for each session varied and were dependent on the activities planned for each session. See Table 1 for supplementary activity equipment.

**Table 1.** Description of Club BCI Activities.

| **Session** | **Activity** | **Activity Description** | **Supplementary Activity Equipment** |
|---|---|---|---|
| Session 1 | Painting | Participants painted on a collection of canvases using robot balls (Sphero©). | Sphero© Bolt Coding Robots, Canvases, paint, foam noodles as borders |
| Session 2 | Video Games | Participants played Mario Kart (Nintendo, Japan), a popular racing video game which requires each participant to control a character to complete laps around a specified track. | TVs on stands, prize medals, Mario character costumes |
| Session 3 | Baking | Participants operated stand mixers and pouring device to bake chocolate chip cookies. | Stand mixers, baking utensils, materials and ingredients, chef hats and aprons |
| Session 4 | Boccia | Participants played a modified version of the paralympic sport Boccia, a precision ball sport in which players aim to throw balls as close as possible to the target. Using a BCI-compatible Boccia ramp developed in-house, participants controlled the movement of the ball (left, right, and drop) to knock over bowling pins (Comaduran Marquez et al., 2026). | Boccia ramps, balls, sports wrist bands, prize key rings |
| Session 5 | Disco Dance Party | Participants operated an electric air pump to inflate balloons to create balloon garlands. Participants also controlled music software (start/stop), disco lights, and bubbles for the party. | Balloon pump, balloon stands, balloons, party hats, decorations, bubble machines, disco light machine |

### 2.4. Program Design & Delivery

Club BCI was delivered as a clinical program within the BCI Clinical Service at the Alberta Children’s Hospital (Calgary, Canada). The BCI4Kids research team works in collaboration with the clinical service and provided staffing and technical support for Club BCI. One clinician (AB) and one researcher (AH) collaborated on initial program design with input from patient partners. The program was led by two clinical recreation therapists and an experienced BCI clinical researcher (VK). A research engineering technician (DCM) worked closely with the leads. One-to-one participant support was provided by undergraduate and graduate research students who were trained to use the BCI systems and assistive technologies used in Club BCI, as well as approaches to supporting each participant’s individual needs and preferences.

Club BCI was delivered over five weekly 90-minute sessions. The frequency and duration of each session and the overall program were based on the typical length of BCI sessions (≤90-minutes) and available resources. The program was offered in the summer to align with clinician work hours and research support staff availability, and to avoid missed school time for participants.

Participants were assigned to one of two age-based cohorts of a maximum of four participants. Parents, legal guardians, and/or caregivers were asked to remain outside of the activity spaces to promote a peer-focused and social environment among participants. However, they were required to remain on-site in case of any personal or medical needs and were informed of suitable areas within the hospital in which they could connect or work privately.

Each session consisted of an initial intake (5-10 minutes), BCI training, planned activities, and a wrap-up. BCI setup and training consisted of headset placement, adjustment of electrode contact to achieve acceptable signal quality, and repetition of one participant-specific BCI ‘command’ to train the BCI system to detect these associated brain signals. Participants used familiar, personalized mental commands that they could consistently reproduce, such as imagining a high five, riding a bike, or reaching for candy. Training involved alternating between the participant’s active mental command and a neutral mental state, enabling the BCI system to distinguish command-related brain activity from neutral brain activity. During the wrap-up period, participants had opportunities to share completed activities or creations with peers, parents/caregivers, and celebrate accomplishments. The main planned activities for each session are summarized in Table 1. Activities were carefully selected from an existing suite of previously successful applications to promote social interaction and reduce complexity for both staff and participants (Figure 1).

**Figure 1.**
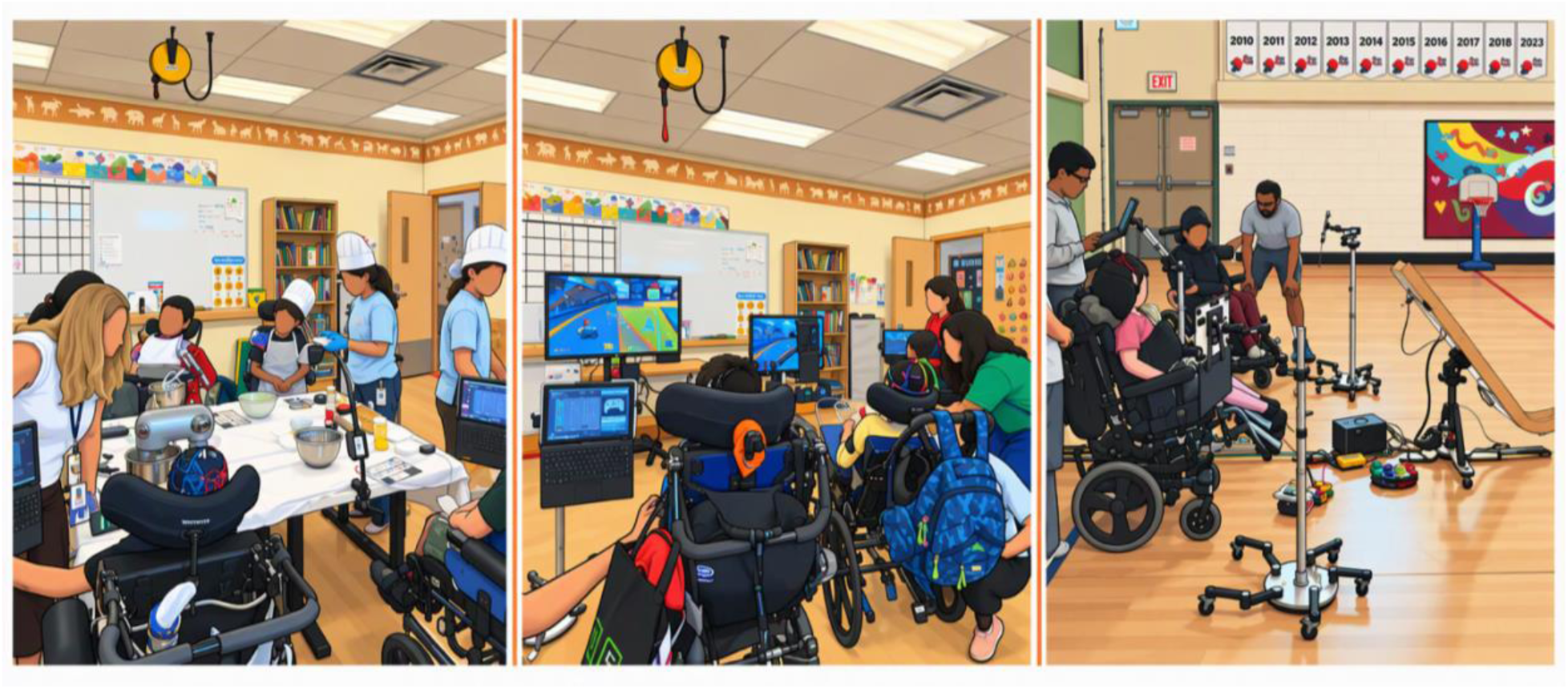
Cartoon-style illustrations of Club BCI sessions. Activities depicted from left to right: baking cookies, playing Mario Kart, and playing Boccia.

### 2.5 Outcome Measures

Outcome measures were be collected at baseline, during weekly sessions, and/or at post-intervention. Table 2 details the outcome measures, including their timing and indications, organized by the RE-AIM framework (Glasgow et al., 1999). Questionnaires were collected at home and online using Qualtrics (Provo, UT) to support flexibility for family scheduling and allow time for child responses. For child-report questionnaires, an additional question asked about who provided the answer (child, parent, or both).

**Table 2.** RE-AIM Outcomes.

|  | **Outcome** | **Indicator** | **Criteria** | **Results** |
|---|---|---|---|---|
| R | Recruitment | % eligible families who enroll | ≥80% | 58.33% (7/12) |
| R | Attrition | Withdrawals after enrollment | ≤10% | 0% |
| R | Participant characteristics | Limited motor function per GMFCS, MACS | 100% Level IV or V; ≥50% Level V | 57% MACS Level V<br>71% GMFCS Level V |
| R | Participant characteristics | Limited community participation at baseline | PEM-CY participation frequency score ≤3/7 | 2.14 (SD 1.01) |
| E | Goal performance | COPM Performance | *p*<0.05 | *p*=0.016 |
|  |  |  | 100% participants mean change ≥2 | 71.4% (5/7) participants |
| E | Goal satisfaction | COPM Satisfaction | *p*<0.05 | *p*=0.016 |
|  |  |  | 100% participants mean change ≥2 | 71.4% (5/7) participants |
| E | Psychosocial impact | PIADS (post-intervention) | “Excellent” mean scores:<br>Total score: ≥60<br>Competence: ≥28<br>Adaptability: ≥12<br>Self-Esteem: ≥20 | 63 (SD 10.2)<br>29 (SD 5.2)<br>13 (SD 2.0)<br>21 (SD 3.1) |
| E | Loneliness | CLSDS (post-intervention) | CLSDS: ≥41 | CLSDS: 61.5 (SD 18.1) |
| E | Sense of belonging | m-PSSM (post-intervention) | m-PSSM: ≥16/20 | m-PSSM: 17.2 (SD 2.8) |
| E | Child engagement | Overall mean PRIME-O score for sessions 4-5 | ≥3 (engaged to a large extent) | 3.45 (SD 0.55) |
| A | Staff | Mean staff-to-participant ratio | ≤3 | 2.47 (SD 0.95) |
| A | Staff Characteristics | Roles | Per session: Session lead (1), recreation therapists (≤2), research students (4), research engineering technician (1) | All sessions staffed according to plans. |
| I | Attendance rate | Attendance rate per session | ≥80% | 82.86% |
| I | Feasibility | Daily total set-up and calibration time | ≤3 hours/day (across 2 sessions) | 3 hours/day |
| I | Feasibility | Session time | <2 hours | 1.5 hours |
| I | Feasibility | Count of sessions with major technology disruptions | Major: <5 | Major: 4/10 |
| I | Fidelity | # sessions completed following planned activity | n=10 | n=8 |
| I | Staff time | Program leads (n=3) hours per session spent during setup, running session, and takedown | Combined time does not exceed 30 hours/day (across 2 sessions) | 21 hours/day |
| I | Acceptability | Mean CSQ-8 (parent) | CSQ-8: ≥24 | CSQ-8: 29.1 (SD 1.6) |
| M | Clinician commitment | Clinical providers able to continue delivery | 100% of clinicians committed | 100% (2/2) clinicians |
| M | Resources to maintain delivery | Documentation of required resources | 100% of sessions | 100% (5/5) sessions documented |
| M | Continued implementation | Administrative commitment and active planning for Year 2 | Regular planning meetings with administrators and clinicians | 5 bi-monthly meetings |

Legend: Grey shading: criteria not met; R: reach; E: effectiveness; A: adoption; I: implementation; M: maintenance; MACS: Manual Ability Classification System; GMFCS: Gross Motor Function Classification System; PEM-CY: Participation and Environmental Measure for Children and Youth; COPM: Canadian Occupational Performance Measure; PIADS: Children’s Psychosocial Impact of Assisted Devices Scale; CLSDS: Children’s Loneliness and Social Dissatisfaction Scale; m-PSSM: modified Psychological Sense of School Membership Scale; CSQ-8: Client Satisfaction Questionnaire

#### Reach

Reach outcomes included recruitment, attrition, and participant characteristics. Caregivers completed a demographic questionnaire and the home and community modules of the Participation and Environment Measure for Children and Youth (PEM-CY) (Coster et al., 2011, 2012). Scores for participation frequency range from 0 (never) to 7 (daily), and scores for involvement range from 1 (minimally involved) to 5 (very involved). Functional classification levels were collected at baseline: Manual Ability Classification System (MACS) (Eliasson et al., 2006), Gross Motor Function Classification System (GMFCS) (Palisano et al., 1997), and the Communication Function Classification System (CFCS) (Hidecker et al., 2011).

#### Effectiveness

The primary effectiveness outcome measure was the Canadian Occupational Performance Measure (COPM) (Law et al., 1990), specifically the Performance score. Using the COPM, two to three individualized goals for social participation or BCI use were identified by caregivers in collaboration with the treating recreation therapist. At least one goal was required to have a participation focus, following a goal library that was provided to support goal setting (see Table 3). Goals were scored by the caregiver on a scale of 1 to 10 for both Performance (how well the goal is performed) and Satisfaction (how satisfied caregivers are with goal performance, a secondary outcome). Changes in mean performance and satisfaction scores were assessed. We considered a score change of 2 or more to be clinically meaningful (McColl et al., 2023).

**Table 3.** Sample participation- and technology use-focused goals included in the “BCI Goal Library”.

| **Participation-focused goals** | **Technology use-focused goals** |
|---|---|
| • Increase number of activities to participate in<br>• Improve child’s ability to participate in meaningful interactions with peers through play<br>• Improve child’s ability to take turns when playing a game with friends or family | • Improve tolerance for BCI training<br>• Improve child’s ability to activate and stop technology more intentionally<br>• Improve child’s recognition of cause and effect<br>• Improve ability to maintain focus when presented with distractions |

Secondary effectiveness outcomes included three child-report questionnaires. At pre- and post-intervention, psychosocial impact was assessed via the Children’s Psychosocial Impact of Assistive Devices Scale (PIADS) (Cunningham, 2018; Jutai & Day, 2002), which includes a total score and scores for three constructs (competence, adaptability, and self-esteem). Loneliness was assessed via the Children’s Loneliness and Social Dissatisfaction Scale (CLSDS) (Asher et al., 1984). Upon discussion with patient partners, the eight filler questions which are included in the original questionnaire but not scored were removed from the CLSDS to reduce participant burden. Sense of belonging within Club BCI was assessed post-intervention by the modified Psychological Sense of School Membership Scale (m-PSSM), which was adapted from (Ferro et al., 2024; Goodenow, 1993). This 4-item scale was chosen for ease of response. Scores ≥16/20 were considered to reflect a high sense of belonging, corresponding to an average item score of 4 on the 5-point response scale.

Participant engagement during Club BCI sessions was assessed by an Occupational Therapist using the Pediatric Rehabilitation Intervention Measure of Engagement – Observation version (PRIME-O) (King et al., 2019). Two PRIME-O assessments were completed: the first at session 2 or 3, and a second at session 4 or 5.

#### Adoption

Adoption was assessed based on staff numbers and roles. Each session was to be staffed by the following roles: Session lead, recreation therapists, research students, and a research engineering technician, while maintaining a low staff-to-participant ratio to provide individualized assistance without disrupting engagement between the participants.

#### Implementation

Implementation outcomes were tracked by the research team. Indicators specific to BCI were included, including session duration and the frequency and severity of technology-related disruptions. Technology-related disruptions were categorized as minor (did not stop activity), moderate (required troubleshooting but resolved), or major (prevented activity for the participant). Acceptability was assessed post-intervention by parents using the Client Satisfaction Questionnaire–8 (CSQ-8) (Larsen et al., 1979). A score of ≥24 was considered to reflect high satisfaction, as this corresponds to an average item score of at least 3 (mostly satisfied) across the questionnaire.

#### Maintenance

Early indicators of maintenance were assessed by the percent of clinical providers indicating they would be able to continue providing Club BCI, creation of session plans, administrative commitment to continue implementation, and active planning for year 2 delivery.

### 2.6 Data Analysis

Descriptive statistics were used to summarize outcome measures and indicators for comparison to pre-defined criteria, as detailed in Table 2. Where available, criteria were based on established thresholds. Exploratory pre–post comparisons for COPM, CLSDS, and PIADS scores were conducted using the Wilcoxon signed-rank test, given the small sample size and non-normal distribution. Statistical significance for exploratory tests was set at p < 0.05. All analyses were performed using Jamovi (version 2.6.45).

## 3. Results

### 3.1. Participant Flow and Characteristics

Of the 12 participants approached, seven aged 8-17 years (mean = 13.1, SD 2.91) enrolled and completed the program as detailed in Figure 2. Baseline participant characteristics are detailed in Table 4. PEM-CY mean participation frequency scores were 3.74/7.00 (SD 0.89) for home participation and 2.14/7.00 (SD = 1.01) for community participation, while mean involvement scores were 3.59/5.00 (SD = 0.87) for home and 3.41/5.00 (SD 0.95) for community.

**Figure 2.**
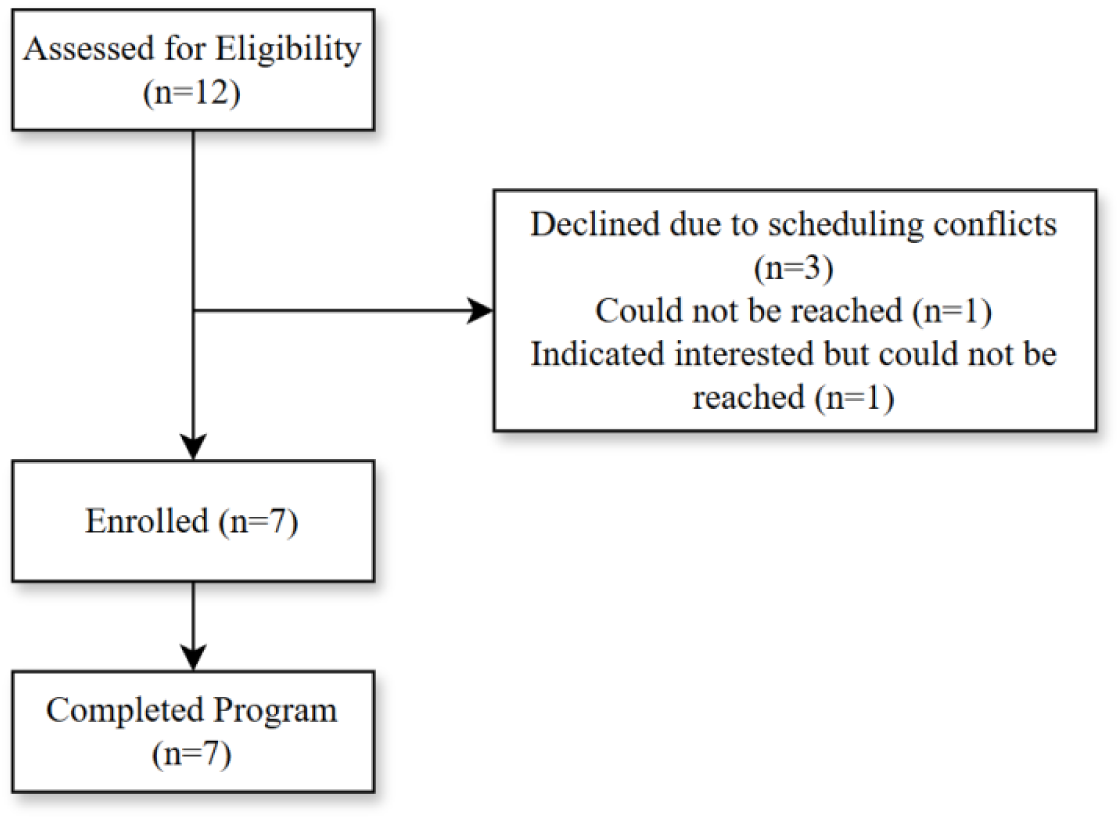
Participant recruitment flowchart.

**Table 4.** Baseline Participant Characteristics.

| **Characteristic** | **Category** | **n (%)** |
|---|---|---|
| Gender | Male | 7 (100%) |
| Primary Diagnosis | Cerebral Palsy | 7 (100%) |
| MACS Score | IV | 3 (43%) |
|  | V | 4 (57%) |
| GMFCS Score | IV | 2 (29%) |
|  | V | 5 (71%) |
| CFCS Score | II | 1 (14%) |
|  | IV | 1 (14%) |
|  | V | 5 (71%) |

Legend: MACS: Manual Ability Classification System; GMFCS: Gross Motor Function Classification System; CFCS: Communication Function Classification System

### 3.2. Primary Effectiveness Outcome

COPM Performance scores increased from pre-intervention (3.07, SD 1.17, n=7) to post-intervention (6.52, SD 2.42, n=7, *p*=0.016), as depicted in Figure 3. Mean change was 3.45 (SD 2.26). COPM Satisfaction scores also increased from pre-intervention (3.83, SD 1.31, n=7) to post-intervention (7.26, SD 1.75, n=7, *p*=0.016), with a mean change of 3.43 points (SD 2.30). For both scores, clinically meaningful improvements (≥2 points) were observed in 5 of 7 participants (71.4%).

**Figure 3.**
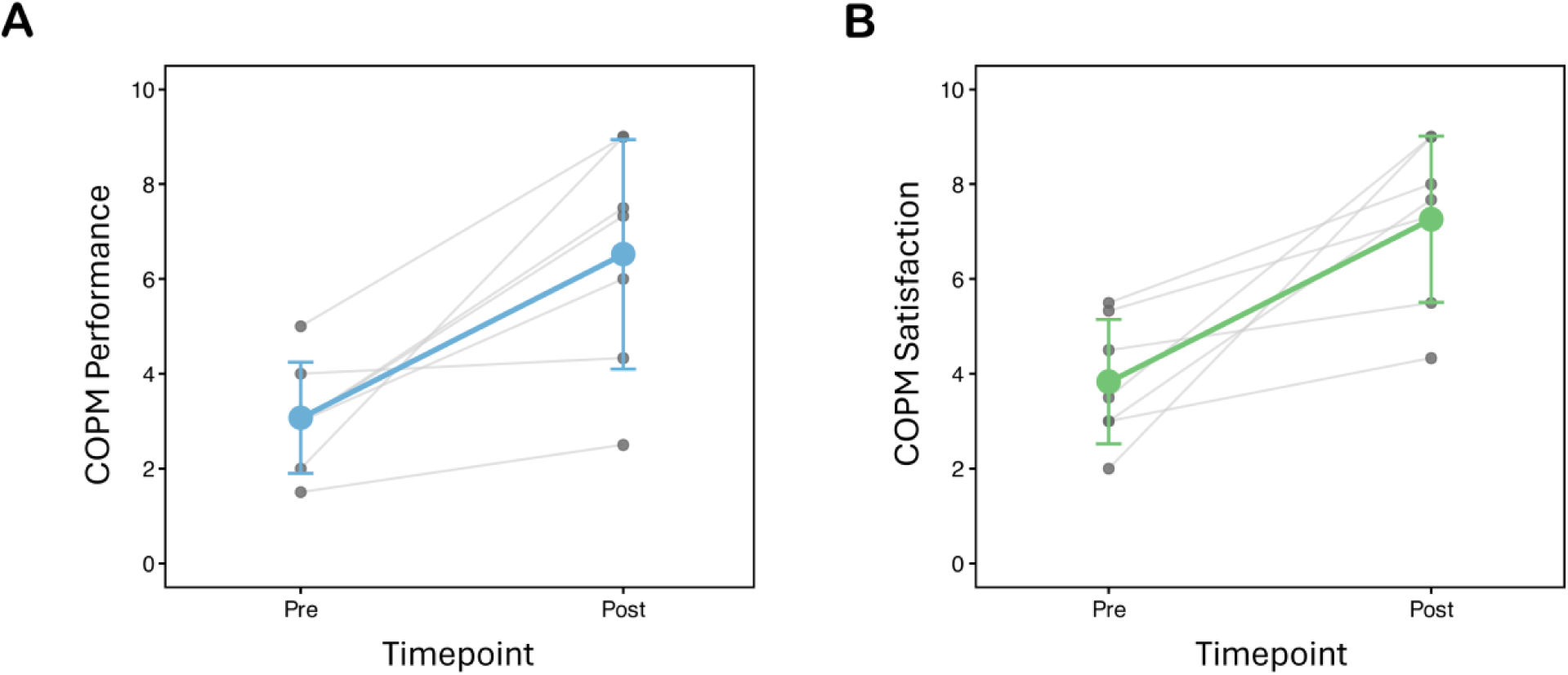
A) COPM Performance and B) COPM Satisfaction pre- and post-intervention.

### 3.3. Secondary Effectiveness Outcomes

Two participants did not complete the child-report questionnaires as their parents did not want to answer on their behalf. CLSDS scores slightly increased from baseline (58.0, SD 12.7, n = 5, range 48.0 to 78.0) to post-intervention (61.5, SD 18.1, n = 4, range 41.0 to 80.0) but were not statistically significant (*p* = 0.423). All children scored at or above the “pass” cut-off of ≥41 at both time points.

Mean PIADS scores increased from 61.4 (SD 8.35, n = 5, range 55.0 to 74.0) pre-intervention to 63.0 (SD 10.2, n = 5, range 54.0 to 75.0) post-intervention, but this change was not significant (*p*=0.410). On average, children reported a high sense of belonging on the m-PSSM (mean = 17.2/20, SD 2.77, n = 5). PRIME-O scores remained stable over the course of the intervention. The mean score for sessions 2-3 was 3.48 (SD 0.46, n = 6), and the mean score for sessions 4-5 was 3.45 (SD 0.55, n = 6), with a score of 4 indicating a great extent of engagement.

### 3.4. Implementation Outcomes

Implementation outcomes for the Club BCI program are summarized in Table 2. Targets were met for all indicators other than recruitment and fidelity to planned activities. Recruitment was lower than the target due to scheduling conflicts and non-response (see Figure 2). Regarding fidelity, the Week 4 sessions required a modification from the main Boccia activity to a contingency activity planned ahead of time (car racing) due to technological difficulties. Table 5 details the technology disruptions throughout the program: Four instances of major technical difficulties necessitated the use of a manual switch.

**Table 5.** Descriptions of minor, moderate, and major technology disruptions.

| **Disruption Severity** | **Definition** | **# Instances** | **Examples** |
|---|---|---|---|
| Minor | Resolved without interrupting activities | 2 | Brief connection lag |
| Moderate | Required brief pause or activity modification | 6 | Long headset setup time, assembling equipment |
| Major | Prevented use of BCI | 4 | Headset connection failure, insufficient electrode contact |

## 4. Discussion

To our knowledge, this is the first evaluation of a group-based BCI program for children. This study demonstrates that children with complex physical disabilities can operate BCIs while engaging in social activities in a group setting. Our findings support the premise that BCIs can be used as an access technology to enable social participation.

Club BCI supported clinically significant improvements in children’s goal achievement centered around social participation and technology use, reflecting the value of participation-based interventions for children with complex physical disabilities. This is in line with current holistic understandings of childhood disability, which shift focus away from more traditional biomedical models aimed at “fixing” impairments; instead, a strengths-based approach to supporting children’s participation in meaningful life activities is emphasized to promote individualized development and functioning (P. L. Rosenbaum et al., 2025). The F-words for Child Development is such a framework that is increasingly adopted to guide interventions in this approach. The F-words highlight the interconnected nature of fun, friends, family, fitness, functioning, and future (P. Rosenbaum & Gorter, 2012). Within Club BCI, components of friends (social connection, belonging), fun (engagement), functioning (skill acquisition), fitness (mental focus, sports and gaming), family (supporting attendance, peer support opportunity), and future (goals) were interwoven and likely contributed to positive outcomes.

The delivery of Club BCI met most pre-set targets for implementation outcomes, including high attendance and no attrition. The logistics of attending in-person activities can be challenging for children with complex medical conditions (Longo et al., 2020). Despite this, Club BCI attendance suggests strong interest and commitment from participants and families, as also indicated by high session engagement and parent-reported acceptability scores. One patient partner stated that “though it can be difficult to physically go in person, the high attendance also demonstrates the importance of providing their children [with] social experiences… [which] is not something that is easily accessed by this population compared to their peers without physical disabilities”. The recruitment of participants with past BCI lived experience likely improved the chances of attendance and success; still, it should be noted that 5 families declined to participate in the recruitment process.

Technical challenges, such as long headset setup time and insufficient electrode contact, were present but manageable with an on-site technician available at each session. Further, contingency activities (e.g., use of a switch or alternative tasks) were planned, emphasizing the need for flexibility in the design and delivery of programs such as Club BCI. Children with complex physical disabilities experience unique challenges using BCI (Kinney-Lang et al., 2023; Kirton, 2023); ongoing efforts to identify and address population-specific technical limitations are critical to optimizing BCI accessibility and enabling meaningful interaction with the external environment.

Psychosocial impact of BCI use as measured by the PIADS did not significantly change over the intervention period, which may be due to the high baseline scores. Specifically in this study, all participants had prior exposure to BCI technology through involvement in the BCI4Kids research program; thus, families may have entered the study with a positive perspective on BCI technology. This may be why potential barriers to BCI acceptance and adoption in children, such as fatigue, discomfort, and lack of engagement were not reported (Keough et al., 2024; Kinney-Lang et al., 2020). There was also no measurable change in loneliness and social dissatisfaction scores between pre- and post-intervention. These high baseline scores may reflect higher-quality social connections in this sample. Although children participated infrequently in activities at baseline, they reported at least moderate involvement in the activities they did engage in as per their PEM-CY scores, emphasizing quality over quantity of social connections as in alignment with the F-words definition of “Friends”. While increased barriers to social participation are experienced by children with complex physical disabilities (Michelsen et al., 2014; Whitney et al., 2019), quality connections appear possible. Lastly, although interpretation is limited due to the modified use of the measure and its administration only post-intervention in a small sample, the high sense of membership scores observed post-intervention indicate that Club BCI likely fostered a sense of belonging and inclusion for some participants.

Child-report questionnaires were largely completed through proxy-reported measures from families, which may not have fully captured children’s subjective experiences. Although there are numerous condition-specific caregiver tools (e.g., CPCHILD, CP-QoL) explicitly designed for non-verbal, non-ambulant children and validated in multiple languages, these questionnaires remain caregiver-reported (Angelliaume et al., 2025; Narayanan et al., 2006; Wang et al., 2010; Waters et al., 2007). Intentional efforts were made to support child-report in this study, including involving family partners to review questionnaires that could be completed by non-verbal children who can indicate yes or no. Further, we limited the number of questions by selecting short questionnaires and removing any “filler” items, only including response options that could be selected or eliminated with yes/no responses. These strategies supported some but not all participants in our study, and one family declined to complete the child-report questionnaires due to hesitancy towards providing proxy answers. As observations may be particularly valuable for capturing aspects of participants’ experiences in this population (Pickering et al., 2024), we incorporated quantitative observational data of children’s engagement. While we observed signs of engagement, these were not reported by the children themselves. There remains an evident and critical need for validated child-centered outcome measures which are designed specifically for non-verbal and non-ambulatory children.

Throughout this study, we have outlined details of the development and operation of Club BCI with the goal of facilitating reproducibility and implementation of similar programs. The limitations of this study include our small sample size. Further, our reliance on a team with specialized expertise contributed to the success of the present study but may also restrict reproducibility and scalability in environments where such resources are not available. Potential strategies to mitigate these barriers include specialized program plans to detail requirements for each session, staff training protocols and sharing of knowledge across expanding pediatric BCI networks (Kinney-Lang et al., 2020). Future implementation studies are needed to systematically examine contextual barriers and facilitators to program delivery to select and design appropriate implementation strategies that support spread and scale.

Children with complex disabilities must have equitable opportunities to socialize and engage with peers and their environment, and intentional efforts are needed to support these. We have demonstrated that BCI technology is a viable means for non-ambulatory, non-verbal children to enhance their engagement in social activities in a group setting.

## Supporting information

Patient Partner Checklists

## Data Availability

All data produced in the present study are available upon reasonable request to the authors.

## Acknowledgements

The authors express their sincerest appreciation and gratitude towards the children and families of the BCI4Kids program who participated in this study, as well as towards the summer students and clinical staff for their commitment to Club BCI. The authors also express their gratitude towards patient partners whose contributions were fundamental to this study. Lastly, the authors would like to thank members of the BCI-CAN Network – Corinne Tuck, Mursal Rizaey, and Susannah Van Damme – for their contributions to the inception of Club BCI.

## Declaration of generative AI use

The authors sparingly used OpenAI ChatGPT (GPT-5.6) during manuscript preparation for copyediting, including improvements to grammar and clarity. The authors used Copilot to assist in preparing cartoon-style illustrations to replace photographs. The authors have confirmed the originality and accuracy of the manuscript content. The authors have reviewed the terms of use of the AI tool and confirm its suitability for publication. The authors take full responsibility of the integrity of the manuscript, including accuracy of references.

