## Supplemental Materials for "Club BCI: A Social Brain Computer Interface Program for Children with Complex Physical Disabilities"

Supplemental Table 1. PEM-CY Participation and Environmental Outcomes Pre-Intervention

| **Measure** | **Baseline Scores** |
| --- | --- |
| **Home Participation** | |
| Participation frequency (average out of 7) | 3.74 (SD 0.89) |
| Involvement (average out of 5) | 3.59 (SD 0.87) |
| Desire for change (%) | 70 (SD 19.1)% |
| Environmental helpfulness (%) | 81 (SD 11.3)% |
| Environmental resources (%) | 75 (SD 17.3)% |
| Overall environmental support (%) | 79 (SD 7.12)% |
| **Community Participation** | |
| Participation frequency (average out of 7) | 2.14 (SD 1.01) |
| Involvement (average out of 5) | 3.41 (SD 0.95) |
| Desire for change (%) | 64 (SD 31.5)% |
| Environmental helpfulness (%) | 70 (SD 9.28)% |
| Environmental resources (%) | 85 (SD 10.4)% |
| Overall environmental support (%) | 77 (SD 6.07)% |

Abbreviations: PEM-CY, Participation and Environmental Measure for Children and Youth; SD, standard deviation.

Supplemental Table 2. Baseline Demographics

| **Characteristic** | **Category** | **n (%)** |
| --- | --- | --- |
| Child Age | 8-17 years (mean = 13.1, SD = 2.91) | |
| Child Gender | Male | 7 (100%) |
| Child Primary Diagnosis | Cerebral Palsy | 7 (100%) |
| MACS Score | IV | 3 (43%) |
| | V | 4 (57%) |
| GMFCS Score | IV | 2 (29%) |
| | V | 5 (71%) |
| CFCS Score | II | 1 (14%) |
| | IV | 1 (14%) |
| | V | 5 (71%) |
| Urban/Rural Residence | Urban | 6 (86%) |
| | Rural | 1 (14%) |
| Child Race/Ethnicity | White | 7 (100%) |
| Child Language (spoken/understood) | English | 4 (57%) |
| | English + Other | 3 (43%) |
| Household Total Gross Income (CAD) | Prefer not to answer | 2 (29%) |
| | $30,000–$70,000 | 1 (14%) |
| | $71,000–$110,000 | 1 (14%) |
| | >$151,000 | 3 (43%) |
| | >$151,000 | 3 (43%) |
| # Children in Home | 1 | 1 (14%) |

| | | |
| --- | --- | --- |
| | 2 | 2 (29%) |
| | 3 | 3 (43%) |
| | 4+ | 1 (14%) |
| Parent Highest Education | College diploma | 2 (29%) |
| | Bachelor’s degree | 3 (43%) |
| | Graduate/professional degree | 1 (14%) |
| | Prefer not to answer | 1 (14%) |
